# A framework for post deployment fairness auditing in AI-based clinical decision support systems

**DOI:** 10.64898/2026.12.27.26371567

**Authors:** Amit Saha, Jinman Kim, Adam G. Dunn

## Abstract

**Objective:** To develop and evaluate a fairness audit approach for monitoring subgroup performance disparities in clinical decision support models after deployment.

**Materials and Methods:** We simulated post-deployment audits using up to five nonoverlapping evaluation samples to resemble populations that differ across hospitals or over time. We built a tree model for sepsis onset prediction from structured clinical data and a deep learning model for cardiomegaly detection from chest radiographs. To examine the comparative behaviour of each model across the subgroups, we used Fisher–Freeman–Halton exact tests to assess the statistical significance of the difference in recall across subgroup categories and at different decision thresholds. When the audit flags a disparate behaviour, we report the maximum recall gap and compare each category’s false negative rate with the pooled rate for the remaining categories.

**Results:** We applied the framework to the evaluation results of a structured data only and an image only trained model. The audit flagged performance disparities in both tasks. For sepsis onset prediction, disparity was reported for the age and gender subgroups for two samples. For cardiomegaly detection, the audit flagged disparities by race, gender, and insurance status for all the samples.

**Discussion:** The audit framework was applied to detect disparities in models using different data modalities. In practice, health systems could repeat the audit across settings and over time as the populations they serve change.

**Conclusion:** The framework could support post-deployment surveillance of fairness in AI-based clinical decision support by identifying subgroup performance disparities for clinical review.

## Background and Significance

Artificial intelligence (AI) systems are increasingly being approved for use in support of care delivery, with goals to improve the quality, safety, cost-effectiveness, and equity of care. Equity is a key challenge because the ways we measure and address fairness in health AI systems is multi-factorial and dynamic. Fairness depends on the data an AI model is trained on and the way the model is trained [1–3], if the models are localised to the context in which they are deployed, changes in the populations and context after they are deployed, and how their use changes in clinical workflows.[4]

A broad range of methods are used to evaluate the fairness of AI models for clinical decision support during development, and vary by the intended purpose of the model and the forms of input data such as structured data, text, images, or time-series signals.[5] AI-based clinical decision support systems are increasingly being deployed in clinical practice.[6,7] Machine learning models used for clinical decision support are being deployed without strong processes for localisation,[8] which can exacerbate issues with fairness. Frameworks and libraries have been proposed to make reusable software for benchmarking and auditing of fairness of machine learning systems.[9–12]

Once measured, approaches for mitigating disparity in performance include transfer learning, retraining, and drift detection.[3,13–17] Other methods for addressing bias in AI models have been proposed for use once health AI systems have been deployed.[18,19] Despite some recent work examining the potential impact of bias in deployed AI systems for clinical decision support,[20] post-deployment bias detection in clinical decision support remains under examined.[21–24]

Subgroup fairness evaluation is the most common approach for assessing fairness and observational metrics are the most common.[5,25] Equality of opportunity relies on selecting a specific value of difference in the chosen metric (typically the true positive rate) that is considered acceptable between subgroups.[26] This choice itself can become an additional source of biased model behaviour.[27] In the context of clinical decision support system, it measures that the system’s decisions do not adversely affect or alternatively favour one section of the population more than the other. However, differences in true positive rate may also reflect differences in the underlying risk factors rather than a source of bias in the model.[28] Given this limitation, improvements to how equality of opportunity is implemented in practice have been proposed.[28–31]

Drawing on fairness assessment methods and monitoring the performance of clinical AI solutions,[6] our aim was to develop and test a new fairness audit framework designed specifically to measure fairness in deployed AI systems for clinical decision support. The proposed framework is fairness metric agnostic and uses statistical significance testing to infer disparity in subgroup behavior and can be the first step to understand a shift in the behavior of the model post deployment.

## Materials and Methods

Specific goals for the fairness audit framework included a focus on biased model behaviour arising from an absence of equality of opportunity, assumes no access to the training data, and is intended to work across tasks, data modalities, and performance measures. To evaluate the approach, we considered two distinct tasks using two modalities.

### Fairness audit framework approach

Fairness measures capture different aspects of a model’s behaviour and need to be selected carefully relative to the specific task.[32, 33] For example, tasks related to cost-effective screening may value detection of positive cases (risk of underdiagnosis) as many times more important than false positives, especially for vulnerable or marginalised sub-populations. For diagnosis tasks where treatments have substantial side effects, decision support may be more appropriate when false negative and false positive rates are more balanced.

The approach we propose here for the fairness audit framework is based around testing for statistically significant differences in performance between categories, while varying the threshold that balances false positive rate and false negative rates (**Figure 1**). Inputs include tables of populations with reference label (implying the possibility of multiclass classification tasks), the probability for a positive prediction, and other attributes that are used to define subgroups for analysis such as race and ethnicity, sex and gender identity, age group, and other sensitive attributes.

**Figure 1.**
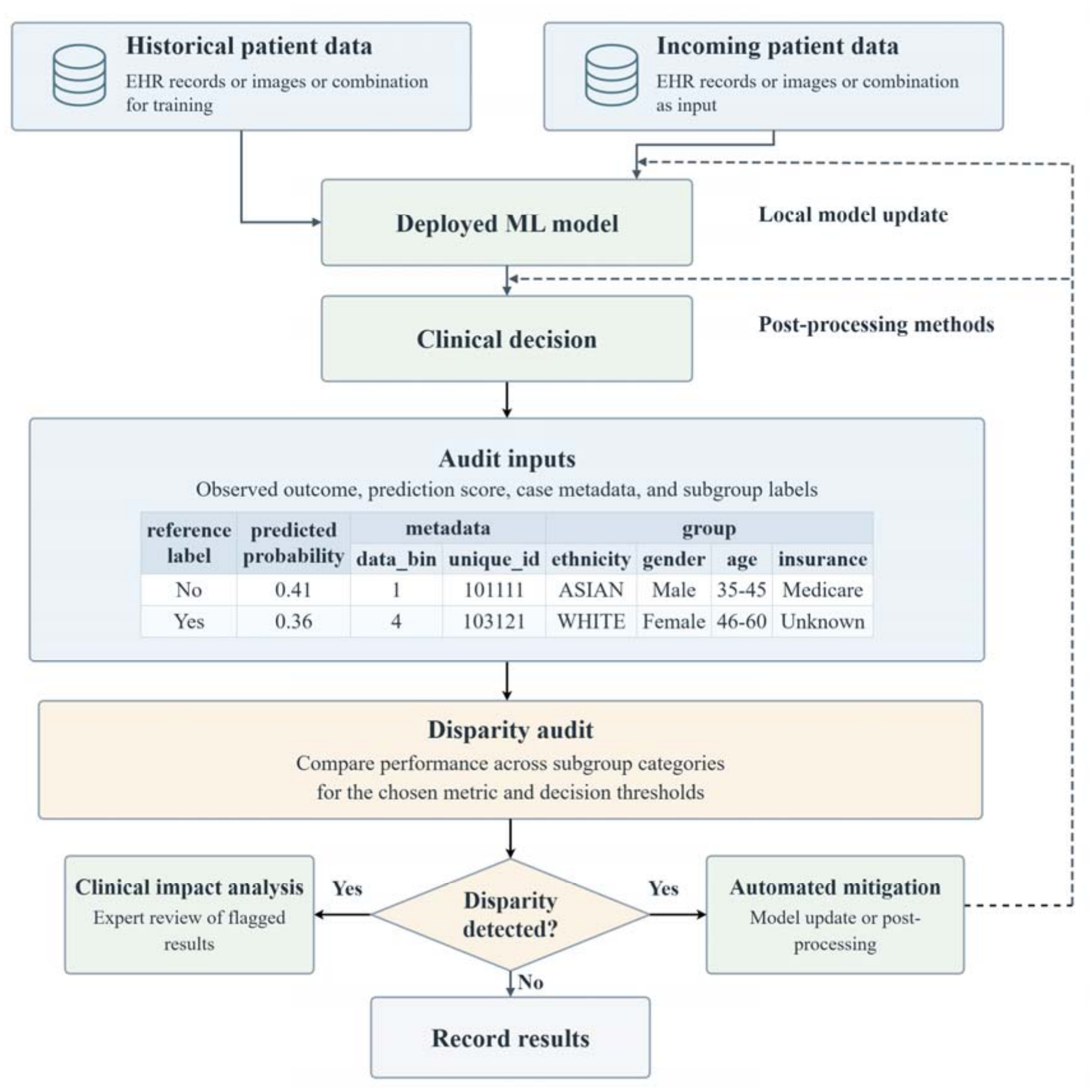
Post deployment audit framework. Reference label is the known true label, and predicted probability is the probability of the positive class as predicted by the model. **Alt text:** A flowchart style figure illustrating how the audit framework fits into the post-deployment lifecycle of a machine learning model. Expected input data format for the audit framework is also shown.

Based on the decision threshold and the performance metric used, the disparity detection algorithm then analyses the data (**Algorithm 1**). Different decision thresholds are used for the analysis as the choice of decision threshold is in itself a potential source for disparate behaviour.[34] The framework performs a threshold sweep containing nine threshold values from 0.10 to 0.50 to allow investigation into the model’s behaviour across a range of thresholds. The specific threshold used is a decision that needs to be locally made and differs from task to task.[35,36]

**Algorithm 1.** Statistical significance-based equality of opportunity disparity detection as measured via true positive rate

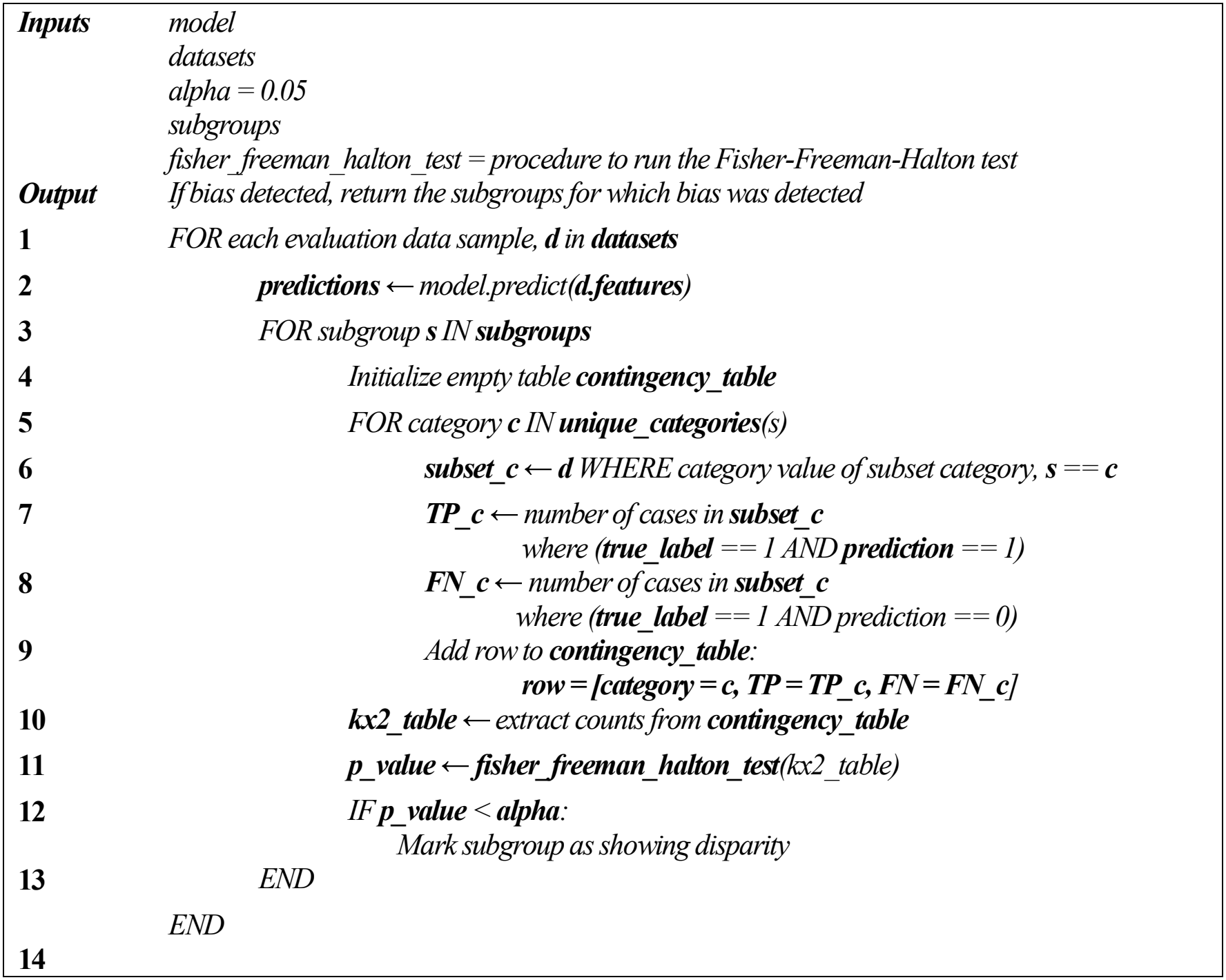

As a reference implementation for the proposed work, we use the true positive rate (TPR, or recall) with the assumption that we want to minimise underdiagnosis and then aim to check if the model satisfies the criterion of equality of opportunity across the categories within each subgroup. Unlike traditional implementations for the equality of opportunity criteria, we do not implement any minimum difference of recall between subgroup categories to aim for. Instead, we define a null hypothesis that the positive prediction of the model is independent of the subgroup category to which a subject belongs. This approach also supports more realistic settings where we expect substantial imbalance in subgroup sizes.

Let Ŷ denote the model-predicted label, Y the ground-truth outcome, and S, a protected attribute with categories:

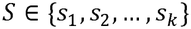

We define the null hypothesis (H_0_) as the conditional independence of the predicted label and subgroup category among the positive ground-truth cases:

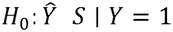

To test this hypothesis, for each subgroup, *S = S_i_*, we construct a contingency table of predicted outcomes versus the subgroup categories restricted to observations with Y=1 for the decision threshold under examination.

We evaluate statistical independence of the rows of this table using the Fisher-Freeman-Holtman test using the contingency table constructed.[37, 38] It calculates the exact hypergeometric probability and is robust when there are small cell counts, as compared to chi-square approximations. A statistically significant result rejects the null hypotheses.

For each sample (representing, for example, a new hospital or a new time-period) and subgroup, the clinical impact is assessed at each decision threshold in terms of the rate of missed positive cases by comparing each category of the specific subgroup to the rest of the categories. Since each threshold is assumed to be a post-hoc operating threshold that the model was operated at, we do not perform any statistical correction such as Holm adjustment, despite testing the same subgroup multiple times for testing the null hypothesis.

### Evaluation test cases

We chose the publicly available, de-identified MIMIC-III, MIMIC-IV and MIMIC-CXR-JPG datasets.[39–42] Access was granted after the authors completed the required CITI training and signed the PhysioNet Credentialed Health Data Use Agreement. We divide the entire dataset into several partitions, ensuring there is no data leakage (data used for training a model was then subsequently not used an assessment of the behaviour of that model and each participant was only represented by one encounter). Each participant is labelled with gender, ethnicity, age group, and type of insurance. In both MIMIC-III and MIMIC-IV, the patient’s biological sex is stored in a field named gender. We thus refer to the subgroup as gender for both datasets. MIMIC-IV data uses race field instead of ethnicity, so we refer to the subgroup as race when referring to MIMIC-IV dataset. For both subgroups, we retrain the category labels as recorded in the datasets.

We considered two diagnostic tasks covering two difference modalities. These were prediction of sepsis onset during a hospital stay and detection of cardiomegaly in patients. The model for sepsis onset prediction is trained and evaluated on structured clinical data and the model for cardiomegaly detection is trained and evaluated on image data. The two modalities cover a large proportion of deployed machine learning based clinical decision support systems and are well studied in the context of clinical decision support systems.[43–47]

To train the model for evaluation for each task, we focused on maximising the TPR. For the sepsis onset prediction, xgboost [48] is used as machine learning model considering its well-known performance and interpretability on structured data modality tasks. For the cardiomegaly detection task, the underlying machine learning model is a convolutional neural network.[49] Hyperparameter tuning was performed using optuna.[50] . We chose a representative model architecture for each modality, rather than the highest performing version as our goal is to illustrate the post-deployment behaviour of machine learning models in general.

The feature set for each task was created separately. For sepsis onset prediction, we used demographics, lab measurements and chart data. For cardiomegaly prediction, we used the x-ray image only. The entire dataset was divided into samples avoiding any data leakage from the training dataset. These data samples are intended as a simulated version of changing populations over time (same setting, new patients) or different settings (deploying a model in a new hospital). Since the patients were sampled from a single site and potentially overlapping time periods, we would expect to see more disparity if the approach is used in more realistic scenarios. The training data for each model was arbitrarily chosen to be the first of all the samples. The trained model was then used to evaluate each of the remaining population samples with no subject data being shared among them.

## Results

### Sepsis onset detection from structured data

For sepsis onset detection, the rate of sepsis incidence varied from 1.7% - 6.1% across the samples. Within each subgroup, incidence across samples was, by gender, 1.2%–5.8% for women and 2.1%–6.3% for men; by age group, 1.2%–6.2% for patients aged ≤46 years, 1.7%–6.3% for patients aged 47 to 75 years, and 1.9%–5.8% for patients aged ≥76 years; by ethnicity, 1.8%–6.4% for White patients, 1.2%–5.2% for Black patients, 1.5%–5.6% for Hispanic patients, 1.8%–7.2% for Asian patients, and 1.3%–5.8% for patients whose ethnicity was recorded as Other (**Table 1**). The data imbalance reflects what we expect from realistic settings and is partially addressed by the statistical testing approach.

**Table 1.** Sample size and sepsis incidence by gender, age group, and ethnicity.

|  | **Training** |  | **Sample A** |  | **Sample B** |  | **Sample C** |  | **Sample D** |  |
| **Characteristic** | **n** | **%** | **n** | **%** | **n** | **%** | **n** | **%** | **n** | **%** |
|---|---|---|---|---|---|---|---|---|---|---|
| Total | 9,055 | 1.7 | 28,859 | 2.2 | 7,315 | 5.0 | 6,436 | 6.1 | 4,132 | 5.4 |
| *Gender* |  |  |  |  |  |  |  |  |  |  |
| Female | 4,047 | 1.2 | 12,669 | 2.0 | 3,176 | 4.7 | 2,886 | 5.8 | 1,785 | 5.7 |
| Male | 5,008 | 2.1 | 16,190 | 2.3 | 4,139 | 5.2 | 3,550 | 6.3 | 2,347 | 5.2 |
| *Age group, years* |  |  |  |  |  |  |  |  |  |  |
| ≤46<br>(Age group 1) | 1,610 | 1.2 | 4,955 | 1.6 | 1,174 | 4.9 | 1,044 | 5.8 | 648 | 6.2 |
| 47–75<br>(Age group 2) | 4,905 | 1.7 | 15,627 | 2.1 | 3,981 | 4.8 | 3,553 | 6.3 | 2,238 | 5.7 |
| ≥76<br>(Age group 3) | 2,540 | 1.9 | 8,277 | 2.5 | 2,160 | 5.3 | 1,839 | 5.8 | 1,246 | 4.5 |
| *Ethnicity* |  |  |  |  |  |  |  |  |  |  |
| White | 6,194 | 1.8 | 20,320 | 2.3 | 5,357 | 5.1 | 4,696 | 6.4 | 3,032 | 5.6 |
| Black | 922 | 1.2 | 2,823 | 1.9 | 624 | 3.5 | 612 | 5.2 | 390 | 4.6 |
| Hispanic | 270 | 1.5 | 876 | 1.5 | 321 | 3.1 | 248 | 5.6 | 159 | 3.1 |
| Asian | 164 | 1.8 | 594 | 2.0 | 223 | 7.2 | 152 | 5.3 | 115 | 4.3 |
| American Indian | 3 | 0.0 | 13 | 7.7 | 9 | 0.0 | - | - | 1 | 0.0 |
| Other | 1,502 | 1.3 | 4,233 | 1.7 | 781 | 5.8 | 728 | 4.8 | 435 | 5.7 |

n, number of samples; %, sepsis incidence, the percentage of samples with a positive label. A dash indicates that the subgroup category was not present in the sample.

The trained model showed disparate behaviour when predicting early sepsis onset for the age and the gender subgroups across different samples. It showed a higher false negative rate for the Age group 3 (75+ years old) for one of the four samples. 12 of 106 positive cases were missed, a false negative rate of 11.3% (Sample D, decision threshold=0.45, **Figure 2**). The maximum recall gap was 9.7%. The other categories when pooled in this sample missed 3.8%. No disparity is noted for the ethnicity subgroup across all the examined decision thresholds **(Supplementary Figure 1)**. Gender disparity was seen when evaluating one sample (Sample B, decision threshold=0.50, **Figure 3**). The model missed 97 of 367 positive cases for Male category, a false negative rate of 26.4%. For the Female category, the model missed 19.3% of the cases.

**Figure 2.**
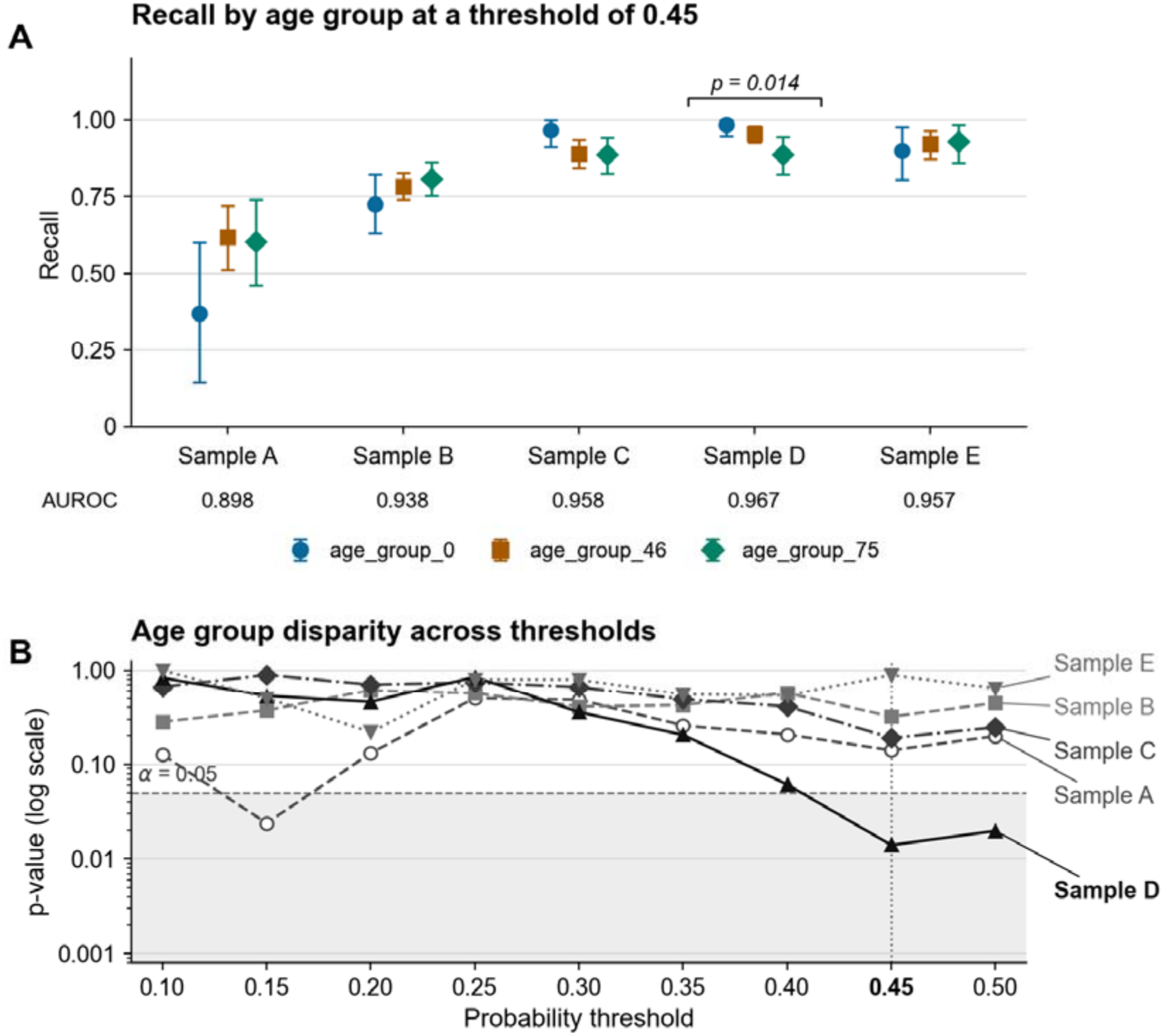
Model performance (recall) for predicting sepsis onset from structured data (A) varies by age group for samples that simulate different time periods or settings (visualised here for threshold 0.45) where performance is significantly lower for the age group labelled “Age group 3” (75+); AUROC shows the model’s overall discrimination power for each sample;(B) the approach detects significant disparity at different threshold values for two samples. **Alt text:** Figure consists of two panels, A and B showing the audit results for the age subgroup for predicting sepsis onset. The panel A shows a disparity was reported for Sample D. AUROC shows the model’s overall discrimination power for each sample. Panel B shows that the audit reported that the most significant difference was observed for Sample D at decision threshold 0.45.

**Figure 3.**
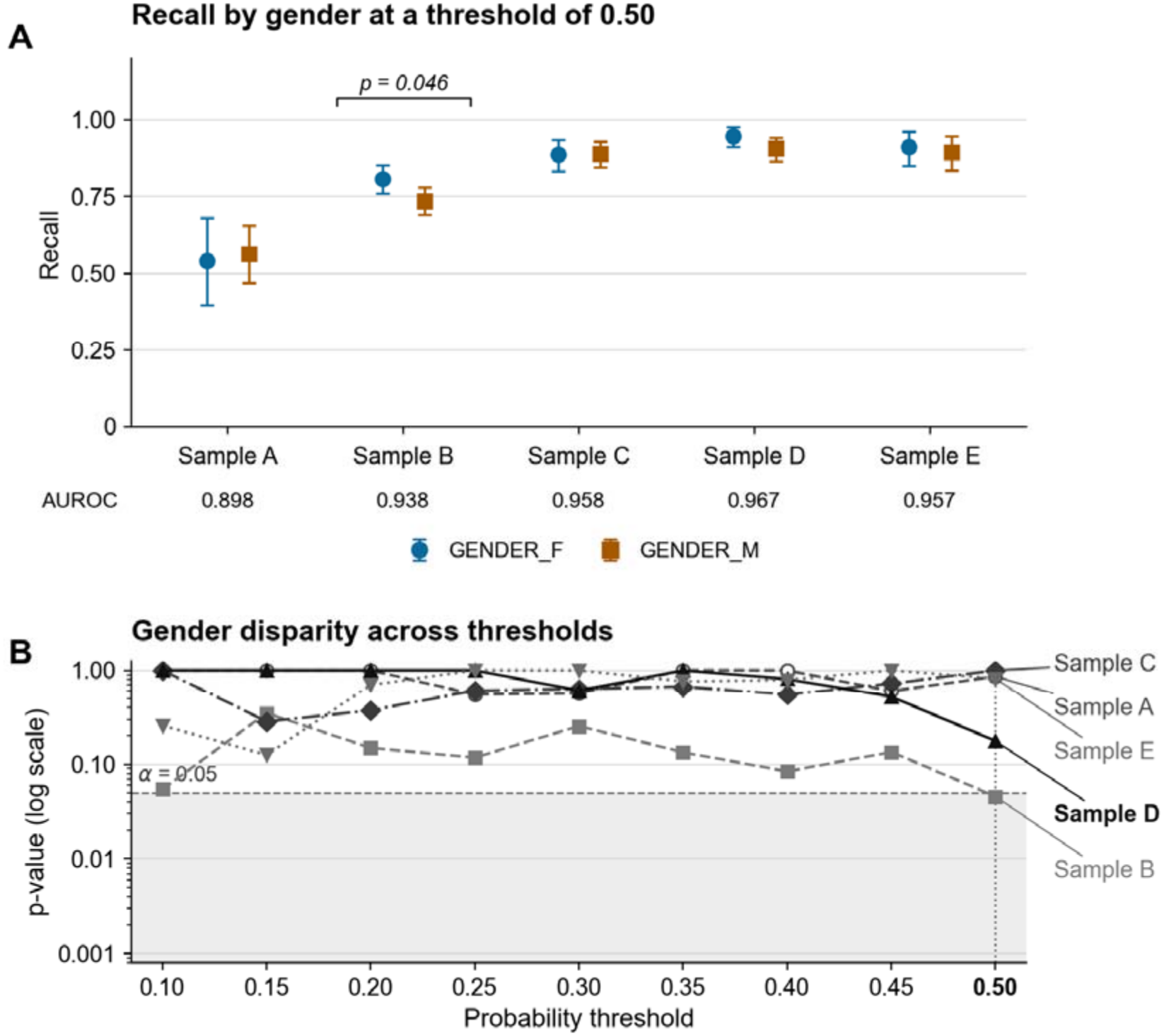
Model performance (recall) for predicting sepsis onset from structured data (A) varies by gender for samples that simulate different time periods or settings (visualised here for threshold 0.50); AUROC shows the model’s overall discrimination power for each sample; (B) the approach detects significant disparity at threshold 0.50; performance is significantly lower for individuals labelled as male. **Alt text:** Figure consists of two panels, A and B showing the audit results for the gender subgroup for predicting sepsis onset. The panel A shows a disparity was reported for Sample B. AUROC shows the model’s overall discrimination power for each sample. Panel B shows that the audit reported that the most significant difference was observed for Sample B at decision threshold 0.50.

In this simulated scenario of sepsis onset, applying the fairness audit framework to each of the samples (assuming they are, for example, testing over contiguous time periods or new deployments in different hospitals) would have detected a disparity for two of the three subgroups with two operating decision thresholds across the five samples. While the framework does not identify the cause of this disparity, each would trigger the need to assess the potential clinical impact and whether automated mitigation (model re-training, a new clinical workflow for a subgroup, or other mitigation approaches such as post-processing methods) is possible.

### Cardiomegaly detection from imaging

For cardiomegaly detection task, the incidence rate varied from 19.2%-27.6% across the samples. Within each subgroup, incidence across samples was, by gender, 19.2%-30.4% for women, 19.3%-24.9% for men, and 17.9%-32.1% for patients whose gender was not recorded; by race, 19.9%-25.5% for White patients, 12.1%-34.1% for Black patients, 14.1%-32.3% for Hispanic patients, 19.7%-29.7% for Asian patients, 22.2%-24.4% for patients whose race was recorded as Other, and 9.7%-32.1% for patients whose race was not recorded; by insurance, 22.9%-28.9% for patients with Medicare, 16.4%-32.0% for patients with Medicaid, 15.9%-17.8% for patients with private insurance, 16.5%-32.8% for patients with other insurance, and 9.7%-32.1% for patients whose insurance was not recorded and 2.5%-16.9% for whom the insurance was recorded as unknown (NaN) (**Table 2**). n, number of samples; %, cardiomegaly incidence, the percentage of samples with a positive label. A dash indicates that the subgroup category was not present in the sample. Record not found represents the included subjects for whom the insurance category was not found in the dataset. Unknown category represents the subjects whose insurance field was set as NaN.

**Table 2.**
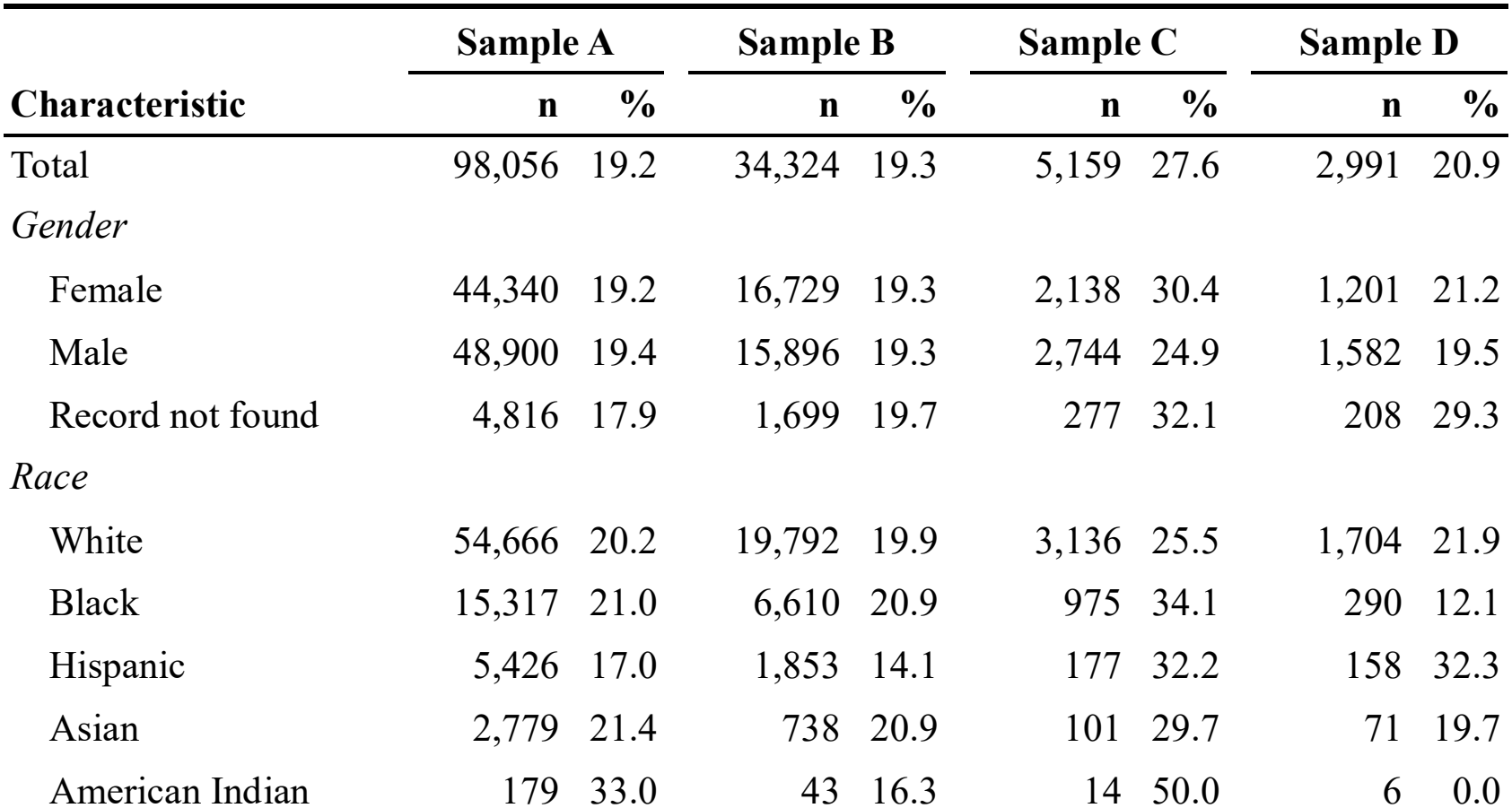
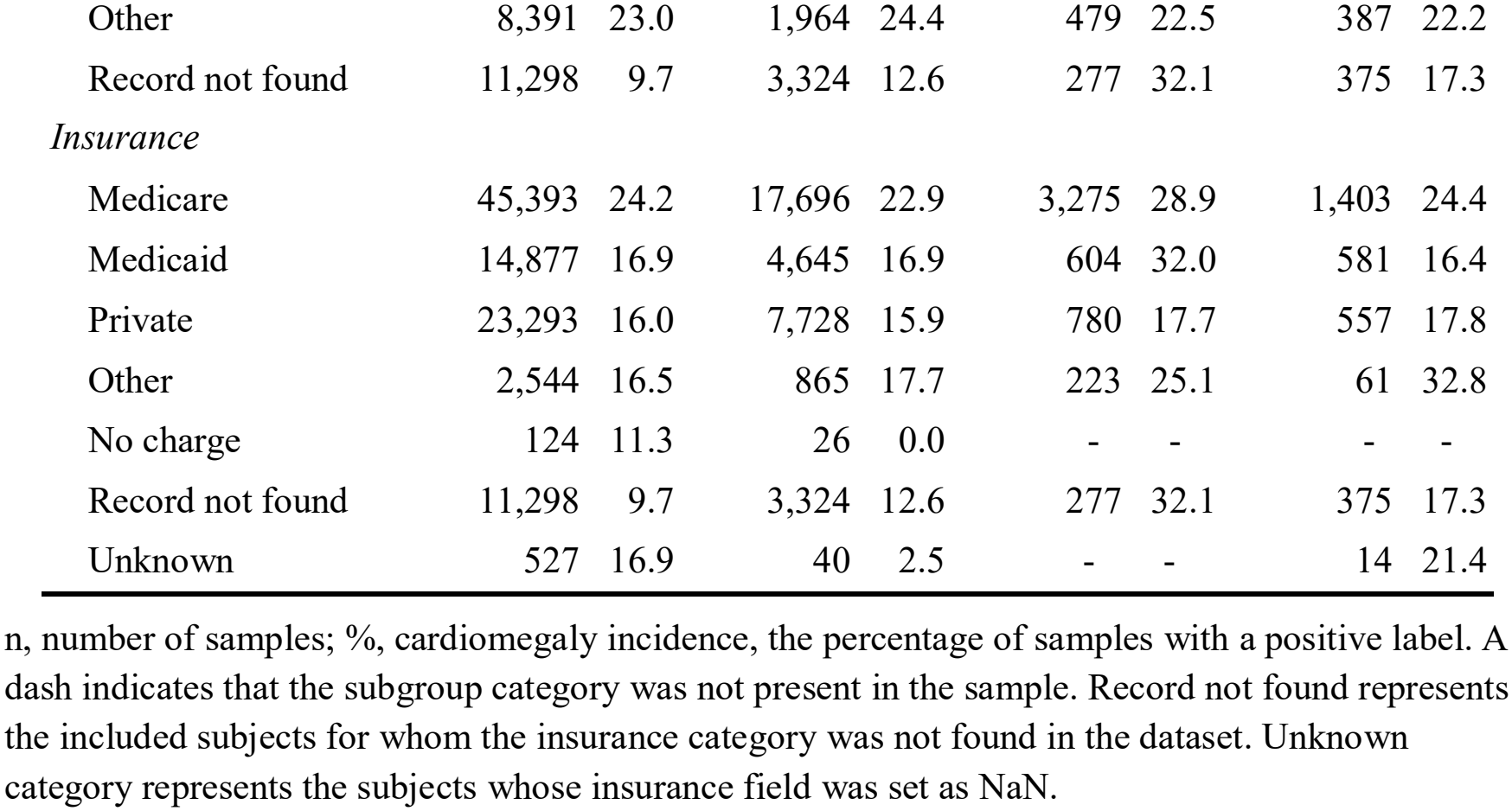
Sample size and cardiomegaly incidence by gender, race, and insurance.

The trained model showed disparate behaviour when predicting cardiomegaly across all subgroups for different evaluation samples. For the race subgroup, the model exhibited disparate behaviour for three of the four samples (decision threshold = 0.30, **Figure 4**). The maximum recall gap for the race subgroup across the samples range from 15.1%-22.5%. For American Indian category in sample B, the false negative rate was 20% higher than the pooled false negative rate. In sample C, the Hispanic category’s false negative rate is 20.0% higher than the pooled false negative rate and is 12.0% higher for the Asian category. For the gender subgroup, disparity is observed in the model’s behaviour for two of the samples (decision threshold=0.30, **Figure 5**). The maximum recall gap is 4.0% and 18.3% for Sample A and D, respectively. For the insurance subgroup, disparity is observed across all samples (decision threshold = 0.30, **Figure 6**). The maximum recall gap varies from 22.6%-39.9%. For Sample A, the No charge category is adversely affected with a 24.0% higher false negative rate than the pooled false negative rate, and the unknown category has a 10.7% higher false negative rate when compared to the pooled false negative rate. For the other categories, the false negative rate varies within 5% relative to the pooled false negative rate. For sample B, the false negative rate for each category varies within 10% of the pooled false negative rate. For sample C the false negative rate for the Private and Other category is higher than the pooled false negative rate (15.0% and 19.4% higher respectively). For Sample D, the false negative rate for the Private category is 18.4% higher than the pooled rate. The false negative rate of the subjects whose insurance status is unknown is 5.4% higher than the pooled rate. For the remaining categories, the false negative rate is lower than the pooled false negative rate.

**Figure 4.**
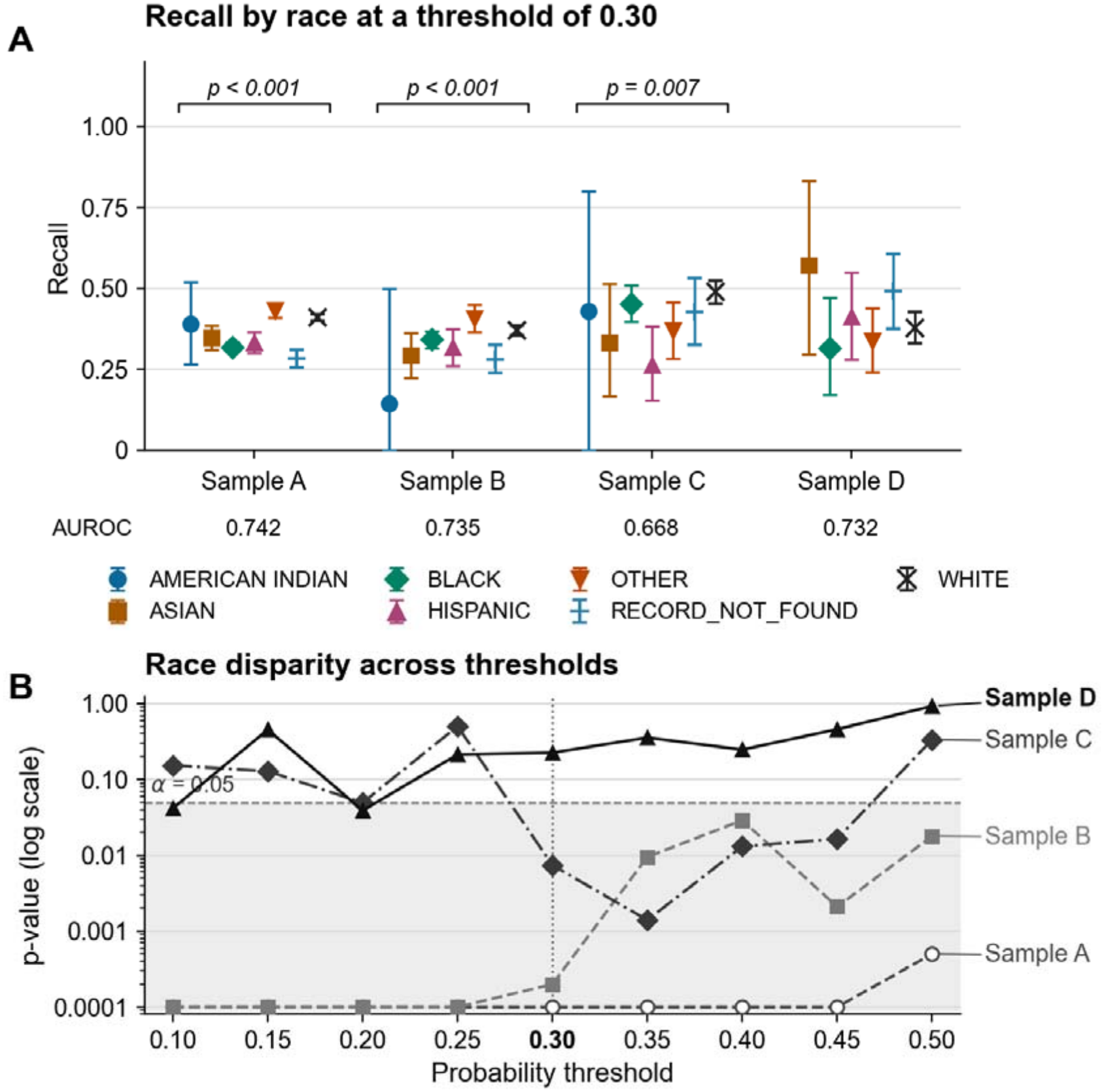
Model performance (recall) for predicting cardiomegaly from images (A) varies by race across samples that simulate different time periods or settings (visualised here for threshold 0.30); AUROC shows the model’s overall discrimination power for each sample; (B) the approach identifies significant disparity in performance for multiple threshold values and samples. **Alt text:** Figure consists of two panels, A and B showing the audit results for the race subgroup for predicting cardiomegaly. The panel A shows a disparity was reported for Samples A, B and C. AUROC shows the model’s overall discrimination power for each sample. Panel B shows that the audit reported that the most significant difference was observed for all the samples at decision threshold 0.30.

**Figure 5.**
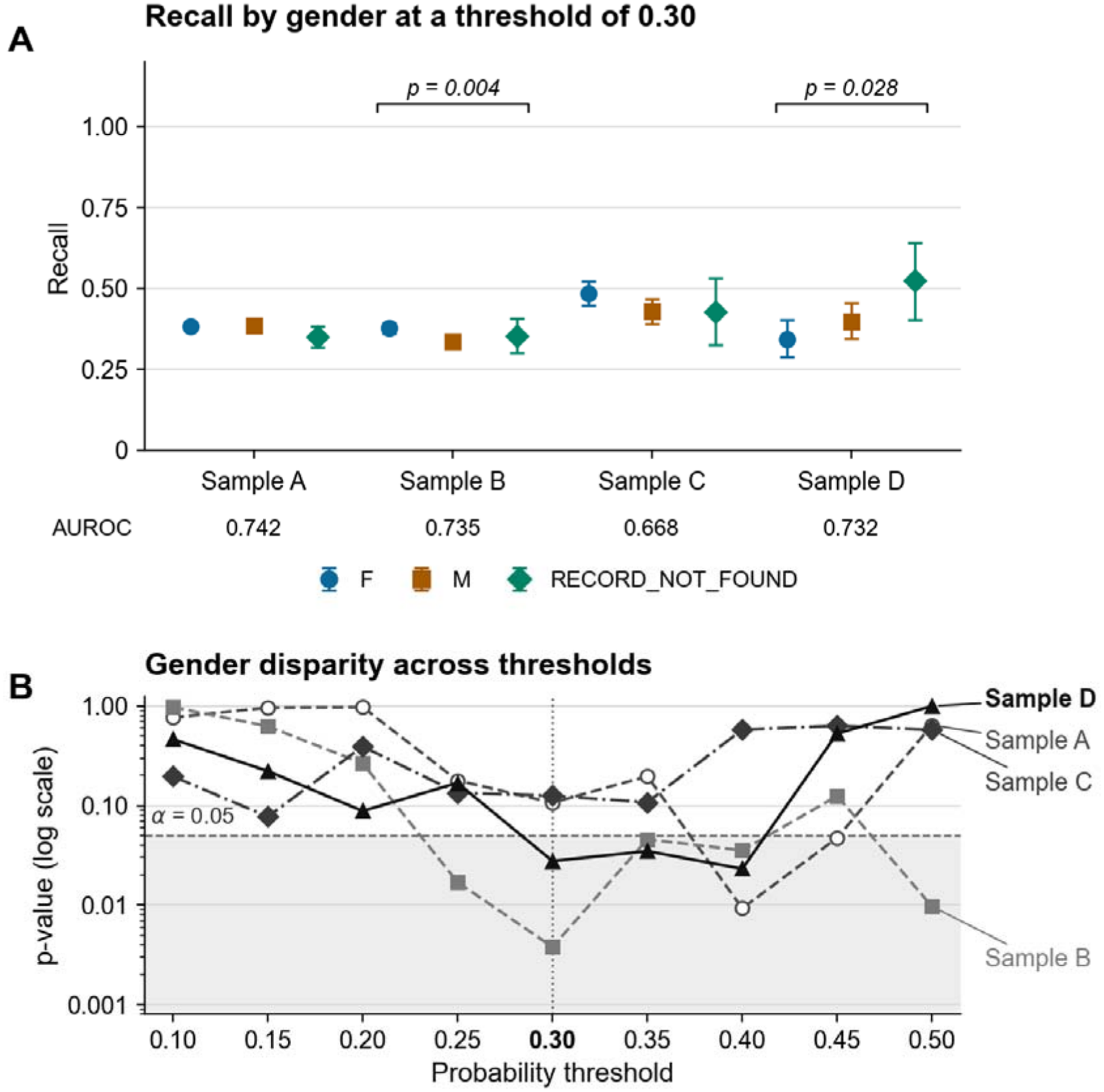
Model performance (recall) for predicting cardiomegaly from images (A) varies by gender across samples that simulate different time periods or settings (visualised here for threshold 0.30); AUROC shows the model’s overall discrimination power for each sample; (B) the approach identifies significant disparity in performance for multiple threshold values and samples. **Alt text:** Figure consists of two panels, A and B showing the audit results for the gender subgroup for predicting cardiomegaly. The panel A shows a disparity was reported for Samples B and D. AUROC shows the model’s overall discrimination power for each sample. Panel B shows that the audit reported that the most significant difference was observed for both samples at decision threshold 0.30.

**Figure 6.**
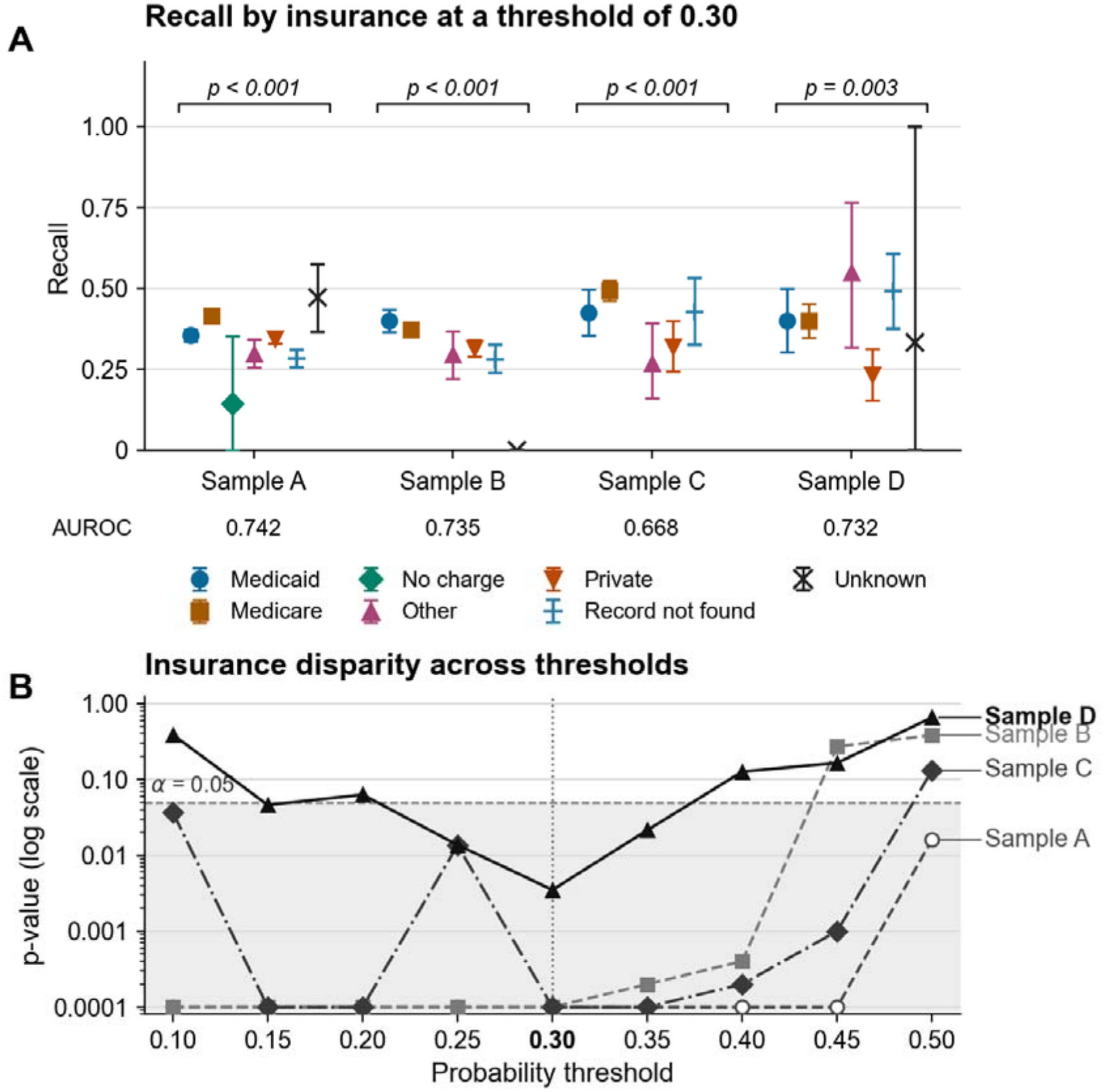
Model performance (recall) for predicting cardiomegaly from images (A) varies by insurance status across samples that simulate different time periods or settings (visualised here for threshold 0.30); AUROC shows the model’s overall discrimination power for each sample; (B) the approach identifies significant disparity in performance for multiple threshold values and samples. **Alt text:** Figure consists of two panels, A and B showing the audit results for the insurance status subgroup for predicting cardiomegaly. The panel A shows a disparity was reported for Samples A, B C and D. AUROC shows the model’s overall discrimination power for each sample. Panel B shows that the audit reported that the most significant difference was observed for all samples at decision threshold 0.30.

In this simulated scenario of cardiomegaly, similar to the previous task, applying the fairness audit framework to each of the samples would have detected a disparity for all the subgroups, for nine decision thresholds across the four samples. While the framework does not identify the reason for the disparity, each disparity detected would trigger the need to assess the potential clinical impact or automated mitigation.

## Discussion

We demonstrated applying our approach for auditing any potential bias in subgroup performance of simulated post deployment scenario of clinical decision support models for structured and image data. The audit revealed the existence of disparity varies in line with existing studies using the same datasets.[46] The framework is designed to support any combination of modalities, choices of sensitive attributes that determine subgroups, and be appropriate for measuring changes in fairness over time in a single setting, or fairness when a system is deployed across multiple settings such as hospitals within a health system. In practice, the framework is proposed be used to audit the model’s results at the threshold that was already chosen for the decision making. Thus, the statistical testing will be conducted on a specific threshold value without any need for correction to account for multiple testing. Hence, we report the disparity across thresholds (Figures 2-6, Panel B) using the raw p-values. We chose the threshold with the least p-value for presenting the recall for each category to visually represent the difference between the values at the specific threshold.

Our work contributes to the growing body of literature incorporating statistical significance approaches in assessing the fairness of machine learning-based decision-making systems.[31, 51–54] Our fairness audit framework differs from other work in that it focuses on ongoing fairness audits in post deployment scenarios where the disparate behaviour can surface only for certain population subgroups at different points of time or when deploying clinical decision support in a new setting. We examine the behaviour of the deployed model over multiple decision thresholds, [34] and provide information from the audit to support a clinical impact assessment.

The results provided by the proposed approach may also support automated methods for addressing fairness. Updating the decision threshold for various population categories as well as other methods can be explored to reduce disparate behaviour.[18,19,34] In addition, if updating the model is possible, the insights can be combined with post-deployment model updating methods such as continual learning and transfer learning,[55–57] or other bias mitigation strategies. [5, 58–60]

The auditing framework is made available as an open-source software toolkit which will make it possible for running the audit on any deployed system. Our proposed auditing framework can be further extended to incorporate synthetic datasets to simulate post deployment scenarios, intersectional subgroups[61] and when subgroup information may not be available. [62–64] Integrating our framework within an agentic AI based approach to fairness auditing is also worth exploring.[65] The disparate behaviour identified can be analysed using explainability techniques such as SHAP, Grad-CAM and saliency maps by building out a secondary machine learning model based using evaluation data. [66–68]

The evaluations had important limitations because we used benchmark data to support reproducibility and chose representative models. Our approach was applied to a simulated post-deployment scenario where we split the data from a single site only and assume access to the sensitive attributes for all subjects. We used representative machine learning models, rather than the variants of the models with bias correction. We also demonstrated the behaviour by examining the behaviour for true positive rate disparity only. Given substantial label and subgroup imbalance in the datasets, the experiments cannot fully determine the contribution of bias from sample imbalance and differences in feature value distributions. However, the use of statistical testing mitigates against major imbalances (much larger differences need to be observed for small sample sizes) and data imbalance is expected in realistic scenarios. Finally, p-value adjustment will need to be considered along with the raw p-values to better guide selection of decision thresholds for post-processing approaches to bias mitigation.

## Conclusion

Clinical decision support systems are affected by fairness in deployment, where a variety of factors can lead to differences in performance for important population subgroups. We developed the fairness audit framework to inspect the behaviour of a machine learning model for disparate behaviour and trigger the need for clinical impact assessments. The framework is independent of fairness methods and performance measures and does not require any pre-defined threshold or other parameters. In experiments across two tasks with two different modalities, we show that the framework triggers for significant disparity across sensitive attributes of patients. Useful extensions of this work would include extending the framework to audit for disparity in intersectional subgroups, integrating explainability tools to understand where differences in performance come from, and augmenting the framework with agents that support ongoing audits and explainability.

## Acknowledgements

The first author is supported by an Australian Government Research Training Program (RTP) Scholarship. AI tools (ChatGPT and Cursor) were used to refine the figures, and as a pair programmer in implementation of the audit framework and creating scripts for local data analysis. The authors manually checked, verified the results and takes full responsibility for the integrity and accuracy of this work.

## Author contributions

AS: Conceptualisation, Data curation, Formal analysis, Investigation, Methodology, Project administration, Software, Writing – original draft, Visualisation; JK: Supervision, Writing – review & editing; AD: Conceptualisation, Methodology, Supervision, Validation, Visualisation, Writing – review & editing.

## Data availability

The audit framework is available as an open-source project at https://github.com/amitsaha/post-deployment-fairness-toolkit. The datasets used in this study are available from PhysioNet to credentialed users who complete the required CITI training and sign the data use agreement. MIMIC-III is available at https://physionet.org/content/mimiciii/, MIMIC-IV at https://physionet.org/content/mimiciv/, and MIMIC-CXR-JPG at https://physionet.org/content/mimic-cxr-jpg/. The data cannot be redistributed by the authors under the terms of the data use agreement.

## Ethics declaration

This study used the MIMIC-III, MIMIC-IV, and MIMIC-CXR-JPG databases, which are publicly available de-identified datasets of patients admitted to the Beth Israel Deaconess Medical Center (BIDMC), Boston, Massachusetts.

The authors completed the required CITI "Data or Specimens Only Research" training and signed the PhysioNet Credentialed Health Data Use Agreement to obtain access. All analyses were conducted in compliance with the terms of this agreement. As the data are de-identified and publicly available, no additional institutional review board approval was required for this study.

