## Supplementary File for "A framework for post deployment fairness auditing in AI-based clinical decision support systems"

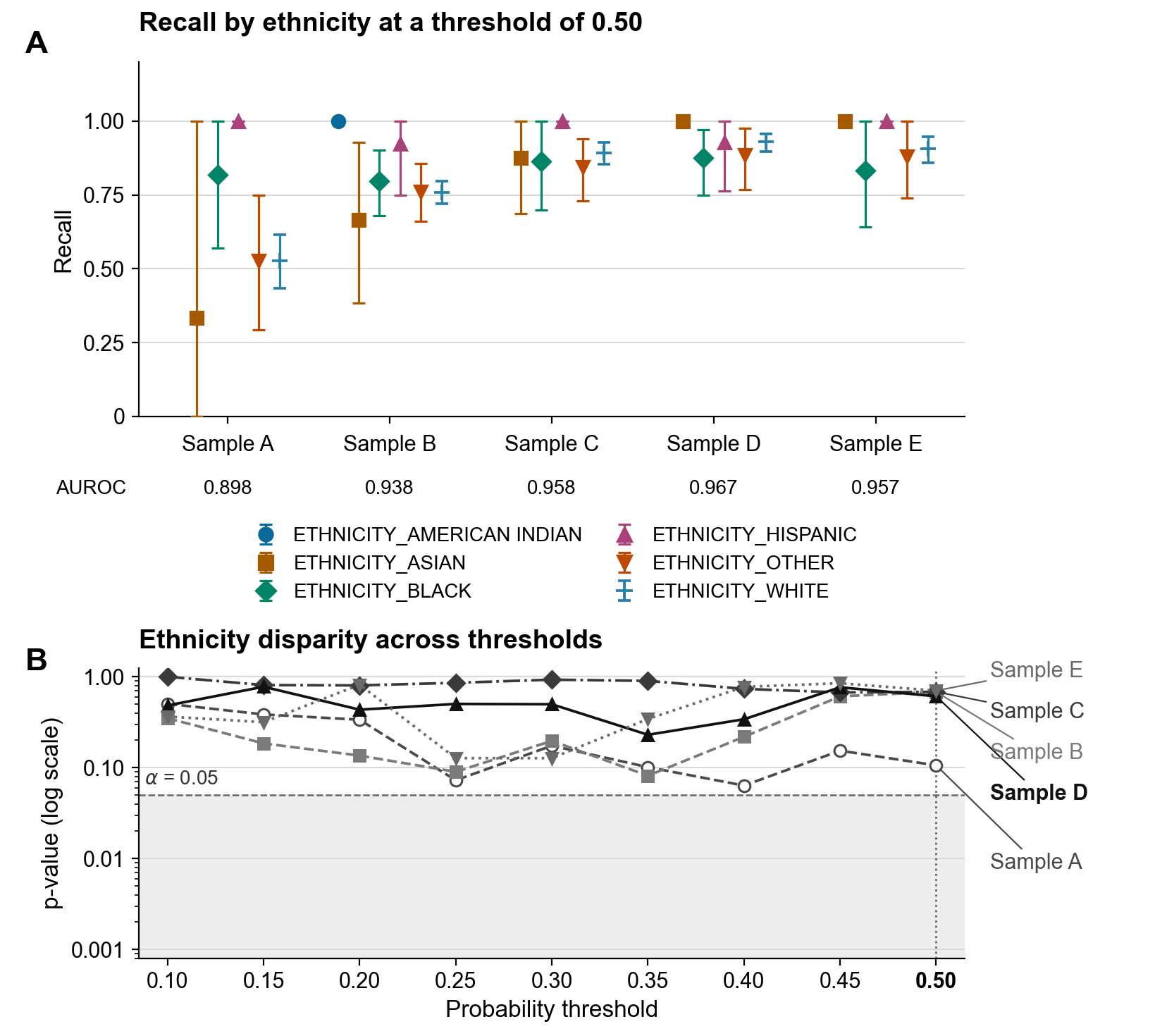

**Figure 1.** Model performance (recall) for predicting sepsis onset from structured data (A) varies by ethnicity across samples that simulate different time periods or settings (visualised here for threshold 0.50); (B) the approach detects no significant disparity for ethnicity across samples.
